# Neurofunctional and Behavioral Responses to Acute Ketamine in Depression During Emotional Face-Matching Task-Based fMRI

**DOI:** 10.64898/2026.12.08.26369864

**Authors:** R Sky Jones, Mark D. Kvarta, Adilah Kirton, Carlos A Zarate, Jennifer W Evans

**Affiliations:** Experimental Therapeutics and Pathophysiology Branch, National Institute of Mental Health, National Institutes of Health

## Abstract

Ketamine produces rapid antidepressant effects in individuals with treatment-resistant depression (TRD), but the acute neural mechanisms underlying its interaction with emotional processing remain poorly understood. In particular, little information exists regarding how task-dependent connectivity is altered by ketamine in the setting of emotional processing, particularly during the period of peak pharmacologic activity. In this randomized, double-blind, placebo-controlled crossover study, 25 unmedicated adults with TRD received intravenous ketamine (0.5 mg/kg) or saline placebo separated by a one-week washout as part of a larger clinical trial. Multi-echo functional magnetic resonance imaging (fMRI) at 3 Tesla was acquired during an emotional face-matching task before, during, and after infusion. Ketamine selectively impaired face-matching performance while sparing non-emotional shape matching, and this impairment was found to be driven by sad but not happy face matching. At the whole-brain level, ketamine increased post-infusion activation in parietal and dorsal frontal regions. Psychophysiological interaction analyses revealed distinct temporal profiles. Specifically, anterior cingulate cortex (ACC) seeds showed increased task-dependent connectivity with occipitoparietal regions during infusion, amygdala and insula seeds showed decreased task-dependent connectivity with parietal regions post-infusion, and fusiform face area seeds showed enhanced task-dependent connectivity with midline and subcortical structures post-infusion. In this context, early task-dependent connectivity disruption in emotion-processing circuits appeared to impair processing of negatively-valenced stimuli with concomitant recruitment of parietal attentional regions post-infusion. This blunting of sad facial affect processing may constitute an early mechanism of ketamine’s antidepressant action.

**Clinical Trials Identifier:** NCT03065335

## Introduction

The discovery that the N-methyl-D-aspartate (NMDA) receptor modulator ketamine produces rapid antidepressant effects represented a foundational change in our understanding of and treatment of depression. The initial randomized, controlled trial demonstrated that a single subanesthetic-dose intravenous infusion of ketamine (0.5mg/kg over 40 minutes) significantly reduced depressive symptoms within hours in individuals with treatment-resistant depression (TRD), with effects persisting for approximately one week.^1^ Subsequent systematic reviews and meta-analyses have repeatedly confirmed the rapid, robust efficacy of both racemic ketamine and its *S*-enantiomer esketamine in individuals with TRD.^2,3^ However, the neural mechanisms underlying ketamine’s acute clinical efficacy remain unknown.

Individuals with depression exhibit pervasive negative biases in perception, attention, and memory for emotional information.^4^ At the neural level, these biases are reflected in abnormal activation within a distributed network of brain regions involved in emotion generation, perception, and regulation. For instance, meta-analyses of functional neuroimaging studies have consistently identified hyperactivation of the amygdala in response to negative emotional stimuli in major depressive disorder (MDD) as well as altered engagement of prefrontal regulatory regions, including the anterior cingulate cortex (ACC) and dorsolateral prefrontal cortex (DLPFC).^5,6^ The amygdala plays a central role in the rapid, automatic detection of emotionally salient stimuli, particularly threat-relevant cues such as fearful facial expressions, and its hyperreactivity in depression is thought to underlie the heightened sensitivity to negative information that characterizes the disorder.^5,7^ Prefrontal regions, particularly the subgenual and pregenual ACC and the DLPFC, are involved in the top-down regulation of amygdala-driven emotional responses, and their dysfunction in depression may reflect impaired cognitive control in addition to emotional reactivity.^8^

Facial emotion processing tasks have become a common probe for studying these circuits alongside functional magnetic resonance imaging (fMRI). Tasks involving the identification or matching of emotional facial expressions reliably engage the amygdala, fusiform face area (FFA), ACC, and prefrontal cortex, and the pattern of activation across these regions differs between depressed participants and healthy volunteers (HVs).^5–7,9^ Notably, normalization of amygdala hyperactivity during emotional face processing has been observed following successful treatment with both conventional antidepressants and rapid-acting interventions, suggesting that this circuit may serve as a biomarker of antidepressant response.^10^

In 20 unmedicated TRD participants who completed an emotional perception task with happy and sad faces, scanned before and 24 hours after a single ketamine infusion, ketamine increased activation in the right caudate during the processing of positive facial expressions; however, the study lacked a placebo control, limiting causal interpretation.^11^ A more rigorous, double-blind, placebo-controlled, crossover study that examined fMRI activation during a dot probe attentional bias task with emotional face stimuli in 33 TRD participants and 26 HVs observed a drug-by-group interaction in several regions, including the anterior cingulate and medial frontal cortex^12^. Specifically, ketamine had opposite effects on brain activation in TRD versus HV participants, and the pattern of activation in TRD participants post-ketamine resembled the pattern observed in HVs post-placebo. A companion study that used an explicit emotional face processing task with the same crossover design found a group-by-drug interaction in a right frontal cluster extending into the ACC and insula, with TRD participants showing elevated activity relative to HVs post-placebo but reduced, HV-like activity post-ketamine.^13^ A group-by-drug-by-task condition interaction further indicated that these effects differed between implicit and explicit emotional processing conditions.

These findings point to a pattern of normalization whereby ketamine appears to reduce the exaggerated neural responses to emotional stimuli that characterize TRD, bringing activity in limbic and prefrontal circuits closer to that observed in HVs. Task-based fMRI studies have also identified ketamine-related modulation of fronto-striatal circuitry in both depressed individuals and HVs as well as modulation of cerebro-cerebellar circuitry during response inhibition, broadening the picture beyond emotion-specific effects.^14,15^

Nevertheless, several critical gaps remain in our understanding of how ketamine acts on emotional processing circuits in TRD. Existing task-based fMRI studies of ketamine in depression have largely examined brain activity at delayed timepoints, typically one to three days post-infusion,^11–13^ but the acute phases of neural change that occur during and following ketamine infusion remain poorly characterized, particularly with regard to ketamine’s interaction with emotional processing. Importantly, several proposed mechanisms of ketamine’s antidepressant action begin to act in timeframes of less than an hour, including the alteration of glutamatergic neurotransmission and α-amino-3-hydroxy-5-methyl-4-isoxazolepropionic acid (AMPA) receptor potentiation, as well as NMDA receptor inhibition leading to eEF2 kinase suppression and increased mTOR-dependent synaptogenesis.^16–20^ Thus, it remains an important question whether changes in emotional processing circuitry are already evident during this acute window or emerge only after downstream neuroplastic processes have taken effect.

Second, fMRI studies examining emotional processing in TRD have relied exclusively on activation analyses and have not examined how ketamine modulates the task-dependent functional connectivity of emotional processing circuits. Activation analyses can localize where ketamine changes the magnitude of the response, but they cannot address how ketamine changes the task-dependent functional relationships between regions. Psychophysiological interaction (PPI) analysis is a method that tests whether the functional connectivity between a seed region and another area of the brain is changed as a function of task context and has not yet been applied in this population. Given that depression is increasingly understood as a disorder of network connectivity rather than focal dysfunction, understanding ketamine’s effects on task-dependent coupling, particularly between limbic structures and prefrontal regulatory regions, is essential for a mechanistic account of its antidepressant effects.^8,21,22^

In this study, individuals with TRD underwent multi-echo 3T fMRI during an emotional face-matching task at three timepoints (baseline, mid-infusion, and post-infusion) relative to intravenous ketamine and placebo infusions. The working hypothesis was that ketamine would alter task-evoked activation and task-dependent connectivity in emotional processing circuits in individuals with TRD, with effects emerging during the acute infusion period and persisting into the post-infusion period.

## Participants and Methods

### Study Design

This was a randomized, double-blind, placebo-controlled crossover study of the effects of subanesthetic-dose ketamine on brain activity and task-dependent functional connectivity during emotional face processing in 25 TRD participants (11F/14M; aged 18-65) (NCT03065335). Participants received intravenous ketamine (0.5 mg/kg) and saline placebo in counterbalanced order, separated by a one-week washout (Figure 1). Infusions were administered over 40 minutes. Blood-oxygen-level-dependent (BOLD) fMRI was acquired during an emotional face-matching task at three timepoints per infusion day: pre-infusion (baseline, −40 min), during infusion (+15 min), and post-infusion (+40 min). Clinical scales were administered at −60, +120, and +230 minutes relative to infusion onset (Figure 1).

**Figure 1.**
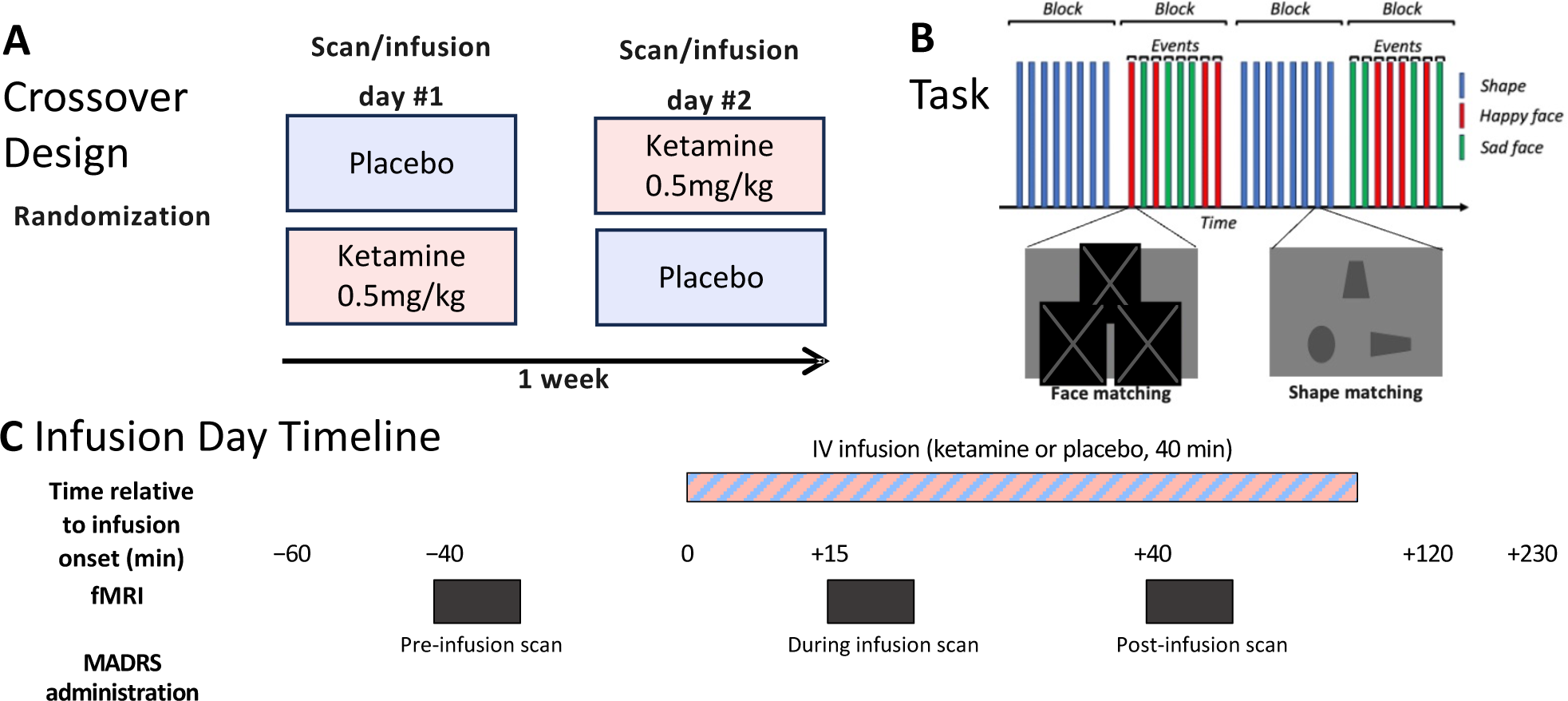
(A) Crossover study design. Participants with treatment-resistant depression (TRD) received intravenous ketamine (0.5 mg/kg) and saline placebo (both over 40 minutes) in counterbalanced order, separated by a one-week washout. (B) [Faces redacted for pre-print] Emotional face-matching task. In each trial, participants were asked to match either faces based on emotional expression (face blocks) or shapes (shape blocks). Each scan comprised 10 blocks of eight events each, with each block alternating between the faces and shapes conditions. Face blocks comprised randomly intermixed happy and sad matching tasks. (C) Schematic of infusion day. Each day included three fMRI sessions (before, during, and after infusion) as well as three Montgomery-Asberg Depression Rating Scale (MADRS) assessments.

Diagnosis was confirmed via the Structured Clinical Interview for DSM-5.^23^ All participants were experiencing a current major depressive episode, had a Montgomery-Asberg Depression Rating Scale (MADRS)^24^ score of 20 or above, and had failed to respond to at least one adequate antidepressant trial or electroconvulsive therapy (ECT) course. Of the analyzed participants, 22 (88%) had 3 or more failed antidepressant trials, in line with the more broadly used definition of treatment resistant depression. Participants were medication-free for at least two weeks prior to scanning (five for fluoxetine, three for aripiprazole). Exclusion criteria included psychotic features, recent substance use disorder, unstable medical conditions, neurological disorders, MRI contraindication, positive urine toxicology, and pregnancy (Table 1, Figure S3). Participants were hospitalized at the NIH Clinical Center in Bethesda Maryland. All procedures were approved by the NIH Institutional Review Board, and participants provided written informed consent.

**Table 1.** Demographics for participants who completed the study.

| **Variable** | **All (N=25)** | **Placebo-first (N=14)** | **Ketamine-first (N=11)** |
|---|---|---|---|
| Age, years, mean (SD) | 35.2 (11.5) | 39.1 (10.8) | 30.4 (10.8) |
| Sex, female, N (%) | 12 (48%) | 6 (43%) | 6 (55%) |
| Race, N (%) | White: 22 (88%)<br>Black or African American: 2 (8%)<br>Unknown: 1 (4%) | White: 13 (93%)<br>Unknown: 1 (7%) | White: 9 (82%)<br>Black or African American: 2 (18%) |
| Ethnicity, N (%) | Not Latino or Hispanic: 23 (92%)<br>Unknown: 1 (4%)<br>Latino or Hispanic: 1 (4%) | Not Latino or Hispanic: 12 (86%)<br>Unknown: 1 (7%)<br>Latino or Hispanic: 1 (7%) | Not Latino or Hispanic: 11 (100%) |
| Baseline MADRS, mean (SD) | 29.4 (4.5) | 29.2 (4.6) | 29.7 (4.6) |
| Failed antidepressant trials, mean (SD) | 5.6 (3.5) | 5.9 (4.1) | 5.2 (2.8) |
| Failed augmentation trials, mean (SD) | 2.3 (3.0) | 2.1 (3.0) | 2.5 (3.1) |
| Prior ECT, N (%) | 5 (20%) | 4 (29%) | 1 (9%) |
| Past hospital admissions, mean (SD) | 1.2 (1.6) | 1.2 (1.7) | 1.2 (1.6) |
| Ketamine infusions received, mean (SD) | 2.0 (0.0) | 2.0 (0.0) | 2.0 (0.0) |
| Usable fMRI scans per participant, mean (SD) | 4.6 (1.5) | 4.3 (1.7) | 5.1 (1.1) |

MADRS: Montgomery-Asberg Depression Rating Scale; fMRI: functional magnetic resonance imaging; ECT: electroconvulsive therapy

### Emotional face-matching task

Participants performed a block-design emotional face-matching task^7^ during fMRI. On each face trial, a target face was presented above two probes and participants selected the probe matching the target’s emotional valence (happy or sad). A shape-matching condition served as a non-emotional control. Each session comprised 10 interleaved blocks (five face, five shape) of eight trials each (Figure 1). Stimuli were presented via PsychoPy.^25^ Reaction time (RT) and accuracy were recorded.

### MR acquisition and preprocessing

Imaging was performed on a 3T Siemens Skyra scanner (Siemens Healthineers, Erlangen, Germany). See Supplement for full acquisition details.

Preprocessing was performed using AFNI (v26.0.11). Multi-echo data were denoised using *tedana*.^26^ Scans were excluded if more than 20% of volumes were censored or if task accuracy fell below 50% for faces or 70% for shapes. The full exclusion flowchart is shown in Figure S3.

First-level GLMs modeled faces vs. shapes (implicit baseline) using optimally combined time series. See Supplement for full model specification.

### Whole-brain task-evoked activation analysis

First-level faces > shapes beta maps were carried to group-level voxelwise linear1 mixed-effects models using *3dLMEr*^27^ with fixed effects of drug, time, drug-by-time, and administration order and random intercepts for subject, drug-by-subject, and time-by-subject (Equation 1). Contrasts tested ketamine versus placebo at each timepoint. Cluster-level correction used 3dClustSim with ACF-based smoothness estimates (voxelwise p<.005, familywise alpha<.05).^28^

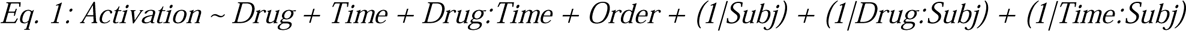

### Whole-brain psychophysiological interaction analysis

PPI analyses were conducted to identify brain regions whose task-dependent functional coupling with each seed region was modulated by ketamine administration. For each seed region, participant, and scan session, a PPI interaction regressor was computed as the elementwise product of the seed BOLD time series and the mean-centered task contrast regressor^29^ representing the [faces > shapes] contrast.

A whole-brain GLM was estimated for each participant, using the same nuisance regressors as in preprocessing for the activation analysis plus several additional regressors: (1) seed time series (physiological regressor), (2) task regressor (psychological regressor), and (3) interaction term of the prior two terms (the PPI term, which is the regressor of interest).

The planned contrasts and cluster corrections were identical to those used in the “Whole-brain Task-Evoked Activation Analysis” subsection; the group-level model was also identical in its construction (Equation 1).

### Region of interest definition and time-series extraction

PPI seed regions were selected for their roles in emotional face processing and depression: the amygdala, insula, and ACC were defined as anatomical regions of interest (ROIs) from the Juelich Brain Cytoarchitectonic Atlas with hemispheres treated separately. The FFA was defined as a functional ROI by querying Neurosynth^30^ for “fusiform face,” thresholding the resulting probabilistic map at >50% probability, and retaining clusters of >200 contiguous voxels, which yielded two bilateral clusters near the left and right fusiform gyri (referred to as FFA cluster 2 and FFA cluster 23 respectively in Table S1).

For each ROI, a 6mm sphere was centered on the voxel of peak group-level task-evoked activation collapsed across drug and timing conditions (Figure S2). The demeaned BOLD time series from each sphere served as the seed for PPI analysis.^31^

### Behavioral analysis

Task performance was assessed using RT and accuracy. Accuracy was computed as proportion correct within each block. Blocks were excluded using the same attention criteria applied during quality control (faces <50%, shapes <70%) or if they had fewer than eight trials. Blocks and trials were excluded using prespecified attention and outlier criteria (see Supplement).

Separate linear mixed-effects models were estimated for each task type (shapes, faces) and emotional valence (happy, sad). Models included fixed effects of drug, timepoint (dummy-coded with baseline as reference), drug-by-timepoint, and administration order, with a random intercept for subject (Equation 2). RT models were estimated at the trial level; accuracy models were fit on block-level proportions aggregated within each drug-by-timepoint cell.

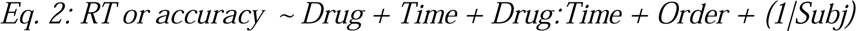

### Clinical response analysis

The MADRS was administered at 60 minutes pre-infusion and at 120 and 230 minutes post-infusion onset. Effects on MADRS score at either 120 or 230 minutes post-infusion was evaluated using linear mixed-effects models, with fixed effects of baseline MADRS score (60 minutes pre-infusion for the corresponding infusion), drug (ketamine, placebo; treatment-coded with placebo as the reference), administration order, and a random intercept for subject (Equation 3).

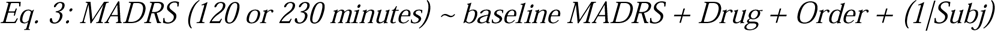

## Results

### Clinical

Ketamine significantly reduced MADRS scores relative to placebo at both post-infusion timepoints. At 120 minutes post-infusion, MADRS scores were significantly lower following ketamine than placebo (β=-3.30, p<.001, 95% CI [−5.11, −1.49], d=-0.43). This effect persisted at 230 minutes post-infusion onset (β=-3.52, p<.001, 95% CI [−5.34, −1.70], d=-0.46). Administration order was not a significant predictor at either timepoint in the model.

### Behavioral

Behavioral time courses are shown in Figure 2.

**Figure 2.**
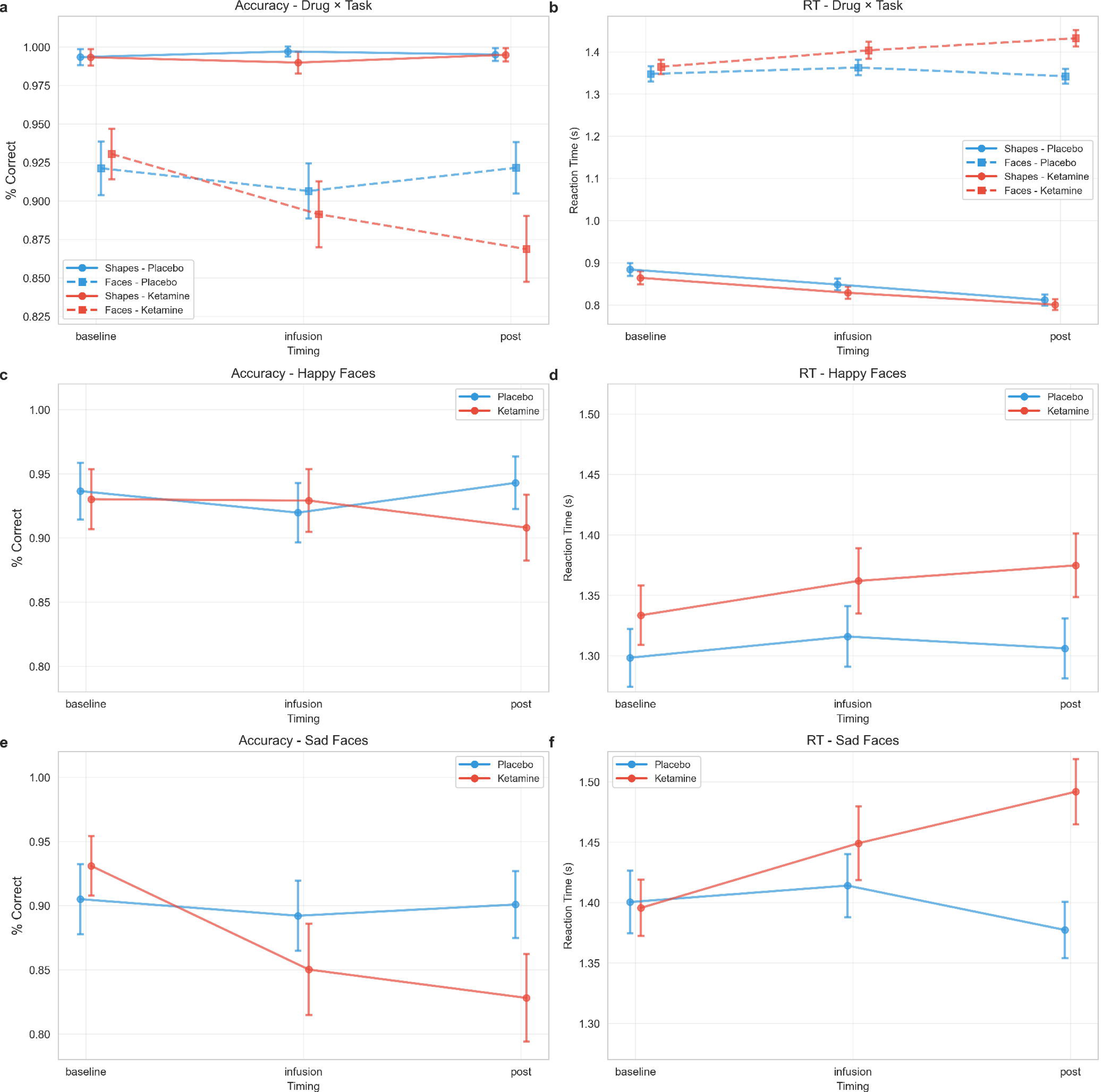
Behavioral performance across infusion timepoints under placebo (blue) and ketamine (red). (a) Accuracy by drug and task type. (b) Reaction time by drug and task type. (c) Accuracy for happy face matching by drug condition. (d) Reaction time for happy face matching by drug condition. (e) Accuracy for sad face matching by drug condition. (f) Reaction time for sad face matching by drug condition. Smaller points represent individual subjects, while larger points are means for a given timepoint and condition.

#### Shapes

Shape-matching accuracy was near ceiling across all conditions (>98%) and showed no significant drug or drug-by-timing effects. Compared to placebo, ketamine reduced RT for shapes (β=-0.026, p=.006). No drug-by-timing interactions were significant for shape RT.

#### Faces

For face-matching RT, significant drug-by-timing interactions emerged at the during-infusion (β=0.045, p=.011) and post-infusion (β=0.071, p<.001) timepoints. For face-matching accuracy, a significant drug-by-timing interaction emerged at the post-infusion timepoint (β=-0.068, p=.004).

#### Happy faces

Happy face RT showed a main effect for drug (β=0.036, p=.043). No drug-by-timing interactions reached significance for either happy face RT or accuracy.

#### Sad faces

Significant drug-by-timing interactions were observed for both RT and accuracy. For RT, interactions were significant at the during-infusion (β=0.058, p=.018) and post-infusion (β=0.112, p<.001) timepoints. For accuracy, interactions were significant at the during-infusion (β=-0.072, p=.036) and post-infusion (β=-0.108, p=.001) timepoints.

Administration order was not a significant predictor in any model.

### Whole-brain task-evoked activation

A significant cluster of increased activation emerged for the ketamine > placebo contrast at the pre-infusion timepoint (41 voxels; mean β: 0.22), with peak β in the right supramarginal gyrus. No significant clusters emerged at the during-infusion timepoint. Six significant clusters were found at the post-infusion timepoint (Figure 3), the largest of which (125 voxels; mean β: 0.23) peaked in the left inferior parietal lobule. A second cluster (74 voxels; mean β: 0.17) peaked in the left inferior parietal lobule, and a third cluster (59 voxels; mean β: 0.17) peaked in the left superior parietal lobule. In the right hemisphere, clusters peaked in the supramarginal gyrus (55 voxels; mean β: 0.20), the superior frontal gyrus (50 voxels; mean β: 0.15), and the superior occipital gyrus (45 voxels; mean β: 0.20). The pre-infusion cluster and post-infusion cluster 4 had an overlap of 7 voxels. The minimum significant cluster size threshold was 32 voxels.

**Figure 3.**
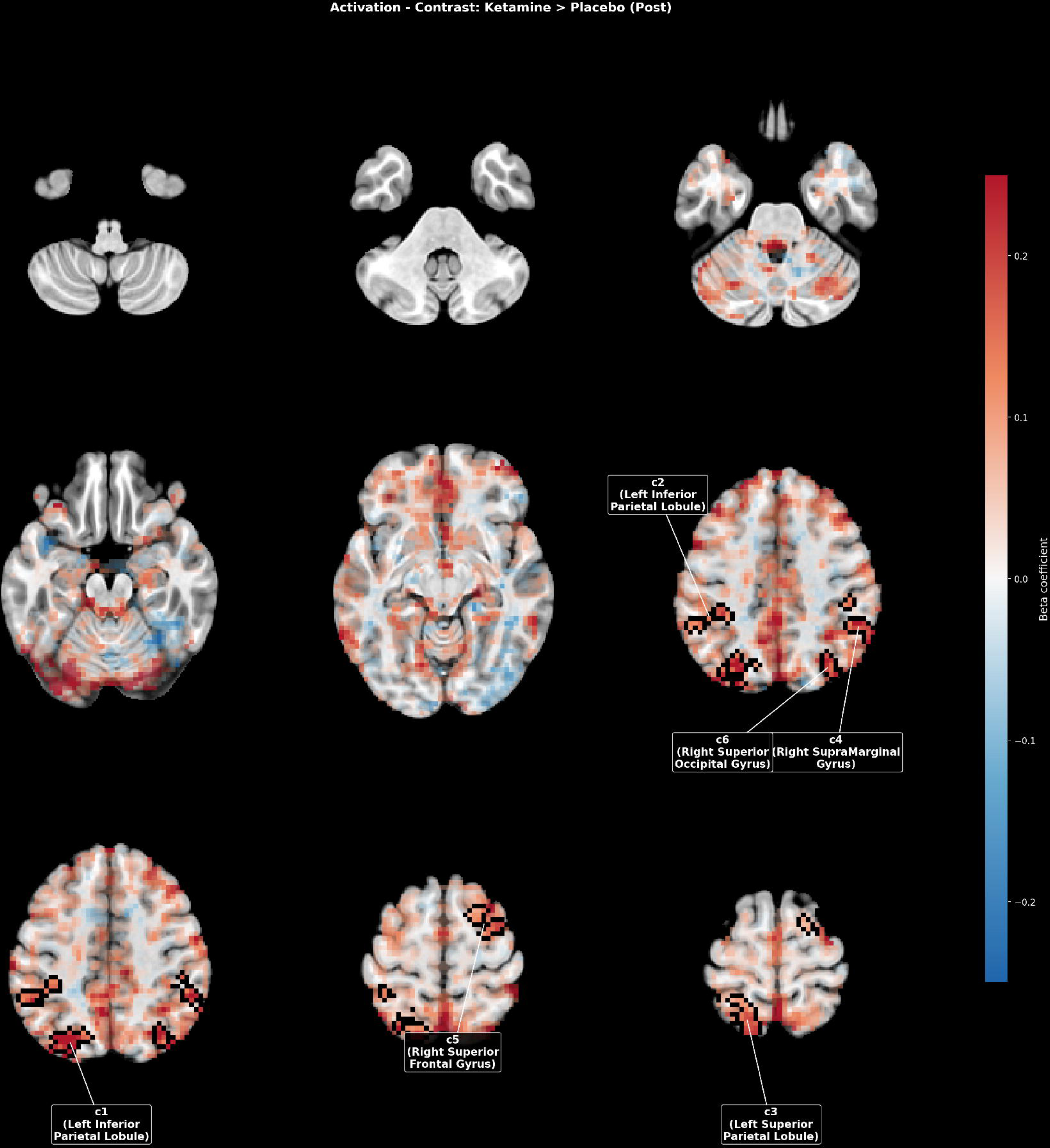
Whole-brain activation for the ketamine > placebo contrast at the post-infusion timepoint. ß coefficients are overlaid on the MNI152 template with transparency scaled by voxelwise p-value. Black outlines denote significant clusters. Each cluster is labeled with its cluster number (per Table 2) and center-of-mass anatomical location.

**Figure 4.**
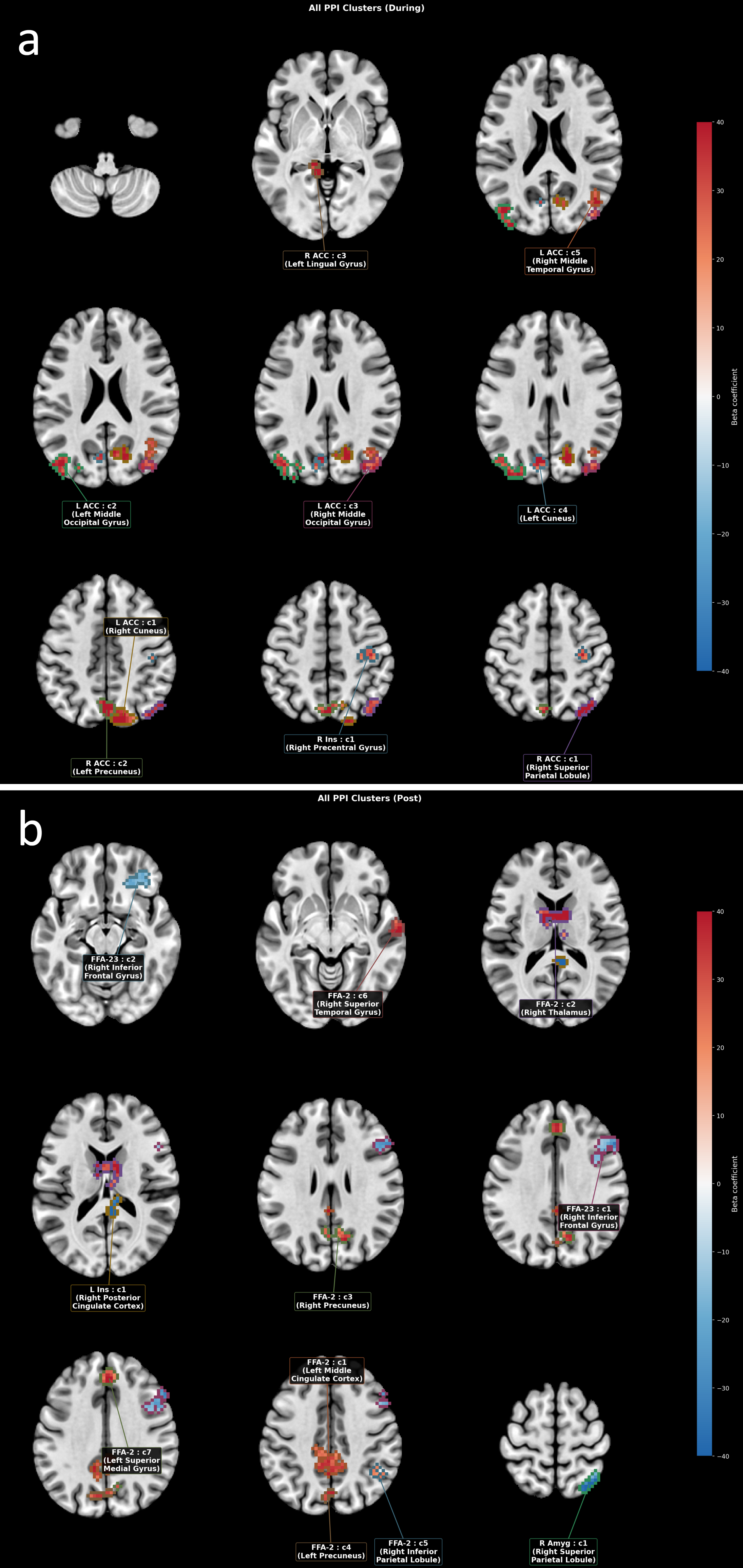
Axial slices displaying all significant psychophysiological interaction (PPI) clusters from the ketamine > placebo contrast at the during- (a) and post- (b) infusion timepoints across all seed regions. Cluster fill color reflects the PPI beta coefficient on a diverging blue–red scale. Each cluster is outlined with a unique border color and labeled with its abbreviated seed name, cluster number (per Table S1), and center-of-mass anatomical location.

**Table 2.** Significant clusters for the whole-brain activation contrast (ketamine > placebo) at each infusion timepoint. Cluster locations are reported at the center of mass. β values reflect the ketamine minus placebo difference in task-evoked blood-oxygen-level-dependent (BOLD) signal.

| **Infusion Timepoint** | **Cluster Number** | **n Voxels** | **Cluster Volume (cu. mm)** | **Mean β** | **Center of Mass Location** | **Peak β** | **Peak β location** |
|---|---|---|---|---|---|---|---|
| Post | 1 | 125 | 3375 | 0.23 | Left Inferior Parietal Lobule | 0.52 | Left Inferior Parietal Lobule |
| Post | 2 | 74 | 1998 | 0.17 | Left Inferior Parietal Lobule | 0.36 | Left Inferior Parietal Lobule |
| Post | 3 | 59 | 1593 | 0.17 | Left Superior Parietal Lobule | 0.31 | Left Superior Parietal Lobule |
| Post | 4 | 55 | 1485 | 0.20 | Right Supramarginal Gyrus | 0.31 | Right Supramarginal Gyrus |
| Post | 5 | 50 | 1350 | 0.15 | Right Superior Frontal Gyrus | 0.39 | Right Superior Frontal Gyrus |
| Post | 6 | 45 | 1215 | 0.20 | Right Superior Occipital Gyrus | 0.36 | Right Superior Occipital Gyrus |
| Pre | 1 | 41 | 1107 | 0.21 | Right Supramarginal Gyrus | 0.33 | Right Supramarginal Gyrus |

All clusters consisted of positive βs, indicating greater task-evoked BOLD signal under ketamine than placebo (see Table 2 for full cluster details).

### Whole-brain psychophysiological interactions

Results from individual seeds are presented below; full cluster details and comprehensive views of all significant clusters are available for both timepoints in Table S1.

#### Left ACC

No significant clusters emerged at the post-infusion timepoint. At the pre-infusion timepoint, a single cluster of decreased task-dependent connectivity (24 voxels; mean β: −58.8) peaked near the left ACC. At the during-infusion timepoint, five clusters of increased task-dependent connectivity emerged: the right cuneus (106 voxels; mean β: 39.7), the left superior occipital gyrus (93 voxels; mean β: 34.1), the right middle occipital gyrus (37 voxels; mean β: 32.1), the left cuneus (29 voxels; mean β: 40.9), and the right middle temporal gyrus (24 voxels; mean β: 34.2). Overlap analysis showed no spatial intersection of the pre-infusion cluster with clusters at other timepoints. The minimum significant cluster size threshold was 24 voxels.

#### Right ACC

No significant clusters emerged at the pre- or post-infusion timepoints. At the during-infusion timepoint, three clusters of increased task-dependent connectivity with the right ACC emerged: the right superior parietal lobule (51 voxels; mean β: 46.9), the left precuneus (40 voxels; mean β: 46.1), and the left lingual gyrus (23 voxels; mean β: 59.6). The minimum significant cluster size threshold was 23 voxels.

#### Left amygdala

No significant clusters were found at any timepoint. The minimum significant cluster size threshold was 25 voxels.

#### Right amygdala

No significant clusters emerged at the during-infusion timepoint. At the pre-infusion timepoint, a single cluster of decreased task-dependent connectivity (28 voxels; mean β: −28.6) peaked in the left supramarginal gyrus. At the post-infusion timepoint, a single cluster of decreased task-dependent connectivity (30 voxels; mean β: −35.7) peaked in the right superior parietal lobule. Overlap analysis showed no spatial intersection of the pre-infusion cluster with clusters at other timepoints. The minimum significant cluster size threshold was 25 voxels.

#### Left insula

No significant clusters emerged at the pre- or during-infusion timepoints. At the post-infusion timepoint, a single cluster of decreased task-dependent connectivity (25 voxels; mean β: −45.3) peaked in the right posterior cingulate cortex. The minimum significant cluster size threshold was 24 voxels.

#### Right insula

No significant clusters emerged at the pre- or post-infusion timepoints. At the during-infusion timepoint, a single cluster of increased task-dependent connectivity (31 voxels; mean β: 26.9) peaked in the right precentral gyrus. The minimum significant cluster size threshold was 25 voxels.

#### FFA Cluster 2 (left hemisphere)

No significant clusters emerged at the pre- or during-infusion timepoints. At the post-infusion timepoint, seven clusters of increased task-dependent connectivity emerged: the left precuneus (106 voxels; mean β: 32.5), the right caudate nucleus (48 voxels; mean β: 38.9), the left precuneus (39 voxels; mean β: 32.7), the left cuneus (39 voxels; mean β: 31.3), the right inferior parietal lobule (26 voxels; mean β: 24.0), the right superior temporal gyrus (25 voxels; mean β: 28.6), and the left superior medial gyrus (25 voxels; mean β: 31.8). The minimum significant cluster size threshold was 24 voxels.

#### FFA Cluster 23 (right hemisphere)

No significant clusters emerged at the pre- or during-infusion timepoints. At the post-infusion timepoint, two clusters of decreased task-dependent connectivity emerged: the right inferior frontal gyrus pars triangularis (75 voxels; mean β: −19.7) and the right superior orbital gyrus (34 voxels; mean β: −20.7). The minimum significant cluster size threshold was 24 voxels.

## Discussion

In this randomized, double-blind, placebo-controlled, crossover study, multi-timepoint fMRI was used to examine the effects of subanesthetic-dose ketamine on behavioral performance, neural activation, and task-dependent functional connectivity during emotional face processing in individuals with TRD. Prior ketamine studies in TRD have largely assessed brain function hours to days after infusion, leaving the acute window poorly characterized; changes in task-dependent connectivity in the context of emotional activation have been similarly understudied. Three salient findings emerged. First, ketamine was associated with worsened face-matching performance over time relative to placebo. In separate valence analyses, significant drug-by-time interactions were deterred for sad faces but not happy faces. Second, ketamine was associated with increased whole-brain activation in parietal and frontal regions during emotional face processing at the post-infusion timepoint, without significant modulation of canonical emotion-processing regions at the whole-brain level. Third, ketamine broadly modulated task-dependent connectivity across multiple seed regions, including altered ACC-occipitoparietal task-dependent connectivity during infusion, reduced amygdala- and insula-based task-dependent connectivity with parietal and default mode regions post-infusion, and enhanced FFA task-dependent connectivity with posterior midline and subcortical structures post-infusion. Importantly, seed placement was not necessarily symmetric across hemispheres, which was most notable in the ACC among the anatomical seeds. The right ACC seed was located dorsally while the left ACC seed was pregenual, and so task-modulated connectivity changes connecting to these regions may reflect modulation of attention to task-relevant facial features and changes in the integration of affective appraisal with visual-attentional processing, respectively.

Importantly, ketamine produced a discernable pattern of behavioral effects across task conditions. Shape matching—a low-complexity visual and motor control condition—was largely unaffected: accuracy remained at ceiling, and the small reduction in RT resulting from ketamine administration was not modulated by infusion timing (during versus after infusion). In contrast, face matching showed significant drug-by-timing interactions for both RT and accuracy, with ketamine-related performance reductions emerging during infusion and persisting or intensifying post-infusion. This contrast argues against a global sedative or psychomotor explanation for the behavioral findings. If ketamine had simply impaired arousal or motor function, comparable deficits would be expected across task conditions. Instead, the selective vulnerability of face matching—a condition requiring higher-order perceptual discrimination and emotional categorization^32^—suggests that ketamine may alter the cognitive or affective processes involved in emotional face processing.

However, any interpretation of impaired sad face processing as therapeutically meaningful must be distinguished from a more general explanation in which ketamine more broadly disrupts the processing of cognitively demanding stimuli. In this context, valence specificity may be at least partly confounded by task difficulty; sad faces are generally more difficult to discriminate than happy faces at baseline,^33^ and ketamine may exert its greatest behavioral effects under conditions that are already more effortful.

The sad specificity of these effects is particularly notable. Sad face-matching showed the most pronounced impairments, with significant drug-by-timing interactions for both RT and accuracy at the during- and post-infusion timepoints. Happy face matching, in contrast, showed no significant interactions. These findings extend a complicated body of literature regarding emotional processing. Most directly, the above pattern extends findings in HVs demonstrating that ketamine selectively impaired recognition of negative emotional expressions while comparatively sparing the processing of positive stimuli.^34^ Prior studies, including two studies originating from the parent protocol of the current study, have also examined the relationship between ketamine and emotional processing in TRD, although substantial differences in task demands, outcome measures, and assessment timing limit direct comparison with the present findings. In contrast to the current study, prior work found that ketamine differentially altered performance in TRD vs HVs during an emotional face-matching evaluation task, with ketamine reducing RT in TRD participants and increasing it in HVs^35^. However, that study did not evaluate whether ketamine differentially affected emotional valence relative to placebo, though baseline performance for negative face evaluation was better in TRD than HVs, and the task was administered 6 to 9 hours after ketamine infusion. Another study that used a dot-probe attentional task found that ketamine did not alter RT bias between TRD and HV participants or across happy and angry valences^36^; notably, sad stimuli were not included, and RT bias rather than RT itself was evaluated. A third study independent of this protocol found no significant change in performance among TRD participants post-ketamine infusion regardless of emotional valence^37^; however, participants were evaluated one day post-infusion, and the tasks assessed response inhibition rather than the emotional matching examined here. These differences may therefore reflect differences in the cognitive demands and timing of the tasks rather than contradictions regarding the effects of ketamine on emotional processing.

In the context of depression, where negative processing biases are a core feature of the disorder, a pharmacological intervention that preferentially attenuates the processing of sad faces is of considerable theoretical interest. The sad specific blunting demonstrated in this task may reflect an early mechanism through which ketamine begins to shift the emotional processing balance away from the negativity bias that characterizes TRD. Notably, the aforementioned study^37^ also evaluated the relationship between reduced negativity bias and antidepressant effects post-ketamine in TRD participants, reporting a large effect size (r=-.66, n=10) that did not reach statistical significance. Nevertheless, the analysis had a small sample size, and the scrambled sentence test used to evaluate bias may not have engaged the same emotional biases triggered during an emotional face-matching task.

The whole-brain activation analysis revealed that, relative to placebo, ketamine was associated with increased task-evoked BOLD signal, predominantly in parietal and dorsal frontal regions at the post-infusion timepoint. First, though, it is important to address the appearance of a single cluster in the right supramarginal gyrus that reached significance at the pre-infusion timepoint, before any drug had been administered. Infusion order was counterbalanced at enrollment, which reduces variance due to both drug carryover and task exposure. However, post-collection exclusions for motion, poor task performance, and other quality-control criteria may have introduced demographic or other imbalances in the scans across time and drug conditions, potentially giving rise to spurious drug-condition differences at baseline. Notably, post-hoc testing for these differences was significant only regarding a difference in age between the placebo-first and ketamine-first groups at the post-infusion timepoint (41.2y vs 29.6y, *p*=.019), though this study was not powered to detect such differences.

Furthermore, the post-infusion supramarginal cluster (cluster 4, see Table 2) shared a 7-voxel overlap with the pre-infusion cluster. While this overlap is small relative to the size of either cluster, cluster boundaries are somewhat arbitrary products of the thresholding and clustering procedure, so the two clusters are likely, though not necessarily, functionally distinct. The possibility that the post-infusion finding is partly driven by the same imbalance or carryover effects that produced the pre-infusion cluster should not be excluded, and this cluster should be interpreted with caution. With this caveat in mind, six significant clusters were found at the post-infusion timepoint. The largest encompassed bilateral inferior and superior parietal lobules, with additional clusters in the right supramarginal gyrus, right superior frontal gyrus, and right superior occipital gyrus. No significant clusters emerged at the during-infusion timepoint. All clusters consisted of positive ßs, indicating greater task-evoked BOLD signal post-ketamine versus post-placebo.

In particular, the predominance of parietal activation warrants attention because these regions are not traditionally considered core components of the emotion-processing network. Rather, the superior parietal lobule is a central component of the dorsal attention network, while the inferior parietal lobule and supramarginal gyri comprise part of the ventral attention network: increased engagement following the end of ketamine infusion during emotional face-matching may reflect greater attentional demand.^38^ This interpretation aligns with our concurrent behavioral findings; if ketamine disrupts the efficient processing of emotional faces, participants may need to deploy additional attentional resources to perform the task, manifesting as greater parietal engagement alongside slower RTs and reduced accuracy. However, it is also possible that this increase in parietal recruitment indicates another process or processes unrelated to either emotional processing or attentional compensation. Indeed, prior studies found that increased activity in portions of the parietal lobe post-ketamine administration correlated with the emergence of perceptual distortions and delusional thinking^39^ as well as dissociative symptoms^40^, at least in HVs, and ketamine also increased frontoparietal activation during mental manipulation of information.^41^ While it is possible that increased parietal use in these contexts reflects the attentional compensation mechanism proposed above, ketamine-induced NMDA receptor blockade may also modulate parietal activity in a task-agnostic manner. It is also important to note that because the faces > shapes condition was collapsed across both happy and sad faces in this analysis, the activation and task-dependent connectivity findings reported here reflect ketamine’s modulation of emotional processing broadly rather than of specific valences. By-valence effects were only investigated through the behavioral analyses presented in this study.

The absence of significant ketamine-related activity modulation in canonical emotion-processing regions—the amygdala, ACC, and insula—at the whole-brain level contrasts with some prior studies that reported ketamine’s effects in these structures, particularly the amygdala^12,42^. The present study examined activation during the ketamine infusion itself and immediately afterward, whereas prior studies reporting limbic effects generally assessed participants 24 hours or more post-infusion, by which point downstream neuroplastic processes may have produced different patterns of regional modulation^17,18^. It is also possible that ketamine’s effects on these regions would have been better captured by connectivity-based analyses (as with the PPI results discussed below), which are sensitive to the changes in interregional coupling that may occur without corresponding changes in local activation magnitude.

Interestingly, PPI analyses revealed widespread ketamine-related modulation of task-dependent connectivity, with distinct temporal profiles across seed regions. Unlike the activation findings, which were confined primarily to the post-infusion timepoint, PPI-connectivity effects were consistently present across both the during- and post-infusion timepoints and involved a broader set of brain structures, including regions traditionally implicated in emotional processing, attentional control, and visual processing. The two ACC seeds occupied functionally distinct subregions: the right ACC, located in the dorsal ACC, may reflect modulation of attention to task-relevant facial features, whereas altered coupling between the pregenual left ACC and occipitoparietal regions may reflect changes in the integration of affective appraisal with visual-attentional processing.

The acute glutamatergic surge (glutamine and glutamate/Glx) induced by ketamine is thought to peak slightly under 30 minutes following infusion onset^43,44^, which places it somewhat after the during (+15 minute) timepoint and somewhat before the post (+40 minute) timepoint. That PPI-connectivity modulation emerged before activation changes is interesting, though from this study alone there is no evidence to suggest whether or how this temporal pattern is related to the Glx surge. However, prior work has suggested that ketamine-related task-dependent connectivity modulation is Glx related but task-evoked activity modulation is not; it was shown that lamotrigine-pretreatment before ketamine infusion—which reduces glutamate signaling—abolished PPI-modulation but did not alter task-evoked activation.^45^ This temporal dissociation seen in our study could also reflect other pharmacologic effects of ketamine beyond glutamate modulation, such as monoaminergic or opioidergic action, and the present data cannot distinguish between these mechanisms. Regardless, these findings suggest that task-modulated activity and task-dependent connectivity are modulated in mechanistically and temporally distinct ways by ketamine, and so characterizing ketamine’s effects on the neural circuitry underlying emotional face processing requires examination of both.

As in the activation analysis, two clusters reached significance at the pre-infusion timepoint, and the same methodological concerns regarding baseline imbalance and carryover apply. The left ACC cluster’s proximity to its own seed further raises the possibility of local artifact. These pre-infusion PPI findings are not interpreted as drug effects.

Despite these intriguing results, several limitations warrant attention. First, the final sample size (n=25) was modest, and though the crossover design improves power, the study may have been underpowered to detect smaller effects. Second, the influence of dissociative symptoms on task engagement during infusion cannot be excluded, though differential decline in matching on the basis of affect argues against dissociation entirely mediating changs in ability. Third, the simplicity of the shape matching task may have contributed to near-ceiling accuracy, limiting the ability to detect meaningful attentional impairment. Fourth, the task used only happy and sad faces, limiting characterization of ketamine’s effects across a broader range of emotional valences. Fifth, the absence of an HV group prevents determination of whether the observed neural changes represent normalization of depressive patterns, overcorrection, or pharmacological effects independent of pathology. Sixth, clinical outcomes were defined differently across comparison studies, limiting direct comparisons. Finally, PPI cannot establish directionality; alternative approaches are needed to characterize effective task-dependent connectivity within the circuits identified here. Additionally, the one-week washout period between infusion sessions may have been inadequate to fully eliminate carryover effects from the first infusion given that the antidepressant effects of ketamine persist for approximately one week^1^, and these may be associated with persistent neural changes.

Another potential limitation concerns ketamine’s effects on neurovascular coupling. While multi-echo independent component analysis denoising improves artifact removal, the BOLD signal remains an indirect measure of neural activity susceptible to ketamine’s vascular effects. The task-linked contrast likely mitigates some condition-invariant physiological effects, but does not fully exclude ketamine-related changes in hemodynamic response amplitude, timing, or neurovascular coupling However, within-subject changes in raw signal intensity in task-independent regions such as V1 were not observed following ketamine administration despite increases in heart and respiratory rates (Figure S1), arguing against overall coupling changes. Still, this does not conclusively rule out drug-induced changes in neurovascular coupling, which would require additional imaging modalities (e.g., arterial spin labeling) to resolve.

## Conclusion

This randomized, placebo-controlled crossover study used multi-echo, multi-timepoint fMRI to characterize the acute effects of subanesthetic-dose ketamine on emotional face processing in TRD. Ketamine selectively impaired behavioral performance on emotional face matching, particularly for sad faces, while sparing non-emotional shape matching. Task-dependent connectivity modulation emerged during infusion across emotion-processing regions including the ACC and insula, preceding the appearance of increased task-evoked activation in parietal and dorsal frontal regions post-infusion as well as further changes in task-dependent connectivity in the insula, amygdala and FFA. The earlier emergence of task-dependent connectivity relative to activation changes suggests that task-dependent connectivity may provide a more rapidly detectable and comprehensive measure of ketamine’s acute neural effects and warrants further investigation as a marker of ketamine-induced neuromodulation.

## Data Availability

All data produced in the present study are available upon reasonable request to the authors.

## Acknowledgements

We gratefully acknowledge the 7SE clinical and nursing teams for their dedicated patient care, with special thanks to Yumi Yi and Elspeth Dwyer for their clinical oversight and patient management throughout the study. We sincerely thank all our patient volunteers for their participation and selfless contributions. This research was supported by the Intramural Research Program of the National Institutes of Health (NIH; ZIAMH002857, conducted under clinical trial NCT03065335). The contributions of the NIH authors are considered Works of the United States Government. The findings and conclusions presented in this paper are those of the authors and do not necessarily reflect the views of the NIH or the U.S. Department of Health and Human Services. Ioline Henter (NIMH) provided invaluable editorial assistance. This work utilized the computational resources of the National Institutes of Health (NIH) high-performance computing (HPC) Biowulf cluster (http://hpc.nih.gov).

