## Supplemental Materials for "Neurofunctional and Behavioral Responses to Acute Ketamine in Depression During Emotional Face-Matching Task-Based fMRI"

Imaging methods

Imaging parameters: Imaging was performed on a 3T Siemens Skyra scanner (Siemens Healthineers, Erlangen, Germany) with a 20-channel head coil. Functional data were acquired using a T2*-weighted multi-echo EPI sequence (repetition time (TR): 2080 ms; echo times (TEs): 14, 28, 41 ms; flip angle: 75 degrees; 3 mm isotropic). A T1-weighted MPRAGE (TR 2530 ms; TE 3.3 ms; flip angle 7 degrees; 1 mm isotropic) was acquired for anatomical registration. Physiologic data (e.g., heart rate, respiratory rate) were acquired to monitor ketamine-induced physiologic changes (Figure S1).

Model specification: For each scan, a general linear model (GLM) was created using the optimally combined time-series in each voxel. Face blocks were modeled using a boxcar function convolved with the canonical hemodynamic response function, with shape blocks as the implicit baseline and button press events included in the model as a gamma function. Volumes were censored for excessive motion (framewise displacement >0.2) or outlier voxels (>10%), and six motion parameters plus their derivatives were included as nuisance regressors. Model parameters were estimated using 3dREMLfit, resulting in a first (subject) level beta coefficient map for each scan.

Block exclusions: Of 1430 blocks, 13 (1.0%) were excluded. Blocks with mean RT >3.0 seconds were also excluded, though no blocks met this criterion. Individual trials with RTs below 200ms or greater than three standard deviations above the sample mean were excluded as outliers. Of 11,358 trials, 99 (0.9%) were excluded.

### Supplemental Figures and Tables

Supplementary Table S1. Significant clusters for the whole-brain psychophysiological interaction (PPI) contrast (ketamine > placebo) at each infusion timepoint. Cluster locations are reported at the center of mass. β values reflect the ketamine minus placebo difference in task-dependent connectivity.

| **Seed** | **Timepoint** | **Cluster Number** | **n Voxels** | **Cluster volume (cu. mm)** | **Mean β** | **Center of Mass Location** | **Peak β** | **Peak β Location** |
| --- | --- | --- | --- | --- | --- | --- | --- | --- |
| L ACC | During | 1 | 106 | 2862 | 39.7 | Right Cuneus | 65.1 | Right Cuneus |
| L ACC | During | 2 | 93 | 2511 | 34.1 | Left Middle Occipital Gyrus | 51.8 | Left Superior Occipital Gyrus |
| L ACC | During | 3 | 37 | 999 | 32.1 | Right Middle Occipital Gyrus | 45.9 | Right Middle Occipital Gyrus |
| L ACC | During | 4 | 29 | 783 | 40.8 | Left Cuneus | 67.9 | Left Cuneus |
| L ACC | During | 5 | 24 | 648 | 34.2 | Right Middle Temporal Gyrus | 55.9 | Right Middle Temporal Gyrus |
| L ACC | Pre | 1 | 24 | 648 | -58.8 | Left Anterior Cingulate Cortex | -80.5 | Left Anterior Cingulate Cortex |
| L Insula | Post | 1 | 25 | 675 | -45.3 | Right Posterior Cingulate Cortex | -82.5 | Right Posterior Cingulate Cortex |
| R ACC | During | 1 | 51 | 1377 | 46.9 | Right Superior Parietal Lobule | 92.8 | Right Superior Parietal Lobule |
| R ACC | During | 2 | 40 | 1080 | 46.1 | Left Precuneus | 73.9 | Left Precuneus |
| R ACC | During | 3 | 23 | 621 | 59.6 | Left Lingual Gyrus | 90.2 | Left Lingual Gyrus |
| R Amygdala | Post | 1 | 30 | 810 | -35.7 | Right Superior Parietal Lobule | -68.0 | Right Superior Parietal Lobule |
| R Amygdala | Pre | 1 | 28 | 756 | -28.6 | Left Supramarginal Gyrus | -38.1 | Left Supramarginal Gyrus |
| R Insula | During | 1 | 31 | 837 | 26.9 | Right Precentral Gyrus | 40.9 | Right Precentral Gyrus |
| FFA Cluster 23 | Post | 1 | 75 | 2025 | -19.7 | Right Inferior Frontal Gyrus (p. Opercularis) | -34.2 | Right Inferior Frontal Gyrus |
| FFA Cluster 23 | Post | 2 | 34 | 918 | -20.7 | Right Inferior Frontal Gyrus (p. Orbitalis) | -32.8 | Right Superior Orbital Gyrus |
| FFA Cluster 2 | Post | 1 | 106 | 2862 | 32.4 | Left Middle Cingulate Cortex | 51.8 | Left Precuneus |
| FFA Cluster 2 | Post | 2 | 48 | 1296 | 38.9 | Right Thalamus | 61.2 | Right Caudate Nucleus |
| FFA Cluster 2 | Post | 3 | 39 | 1053 | 32.7 | Right Precuneus | 49.0 | Left Precuneus |
| FFA Cluster 2 | Post | 4 | 39 | 1053 | 31.2 | Left Precuneus | 48.9 | Left Cuneus |
| FFA Cluster 2 | Post | 5 | 26 | 702 | 24.0 | Right Inferior Parietal Lobule | 33.2 | Right Inferior Parietal Lobule |
| FFA Cluster 2 | Post | 6 | 25 | 675 | 28.5 | Right Superior Temporal Gyrus | 41.4 | Right Superior Temporal Gyrus |
| FFA Cluster 2 | Post | 7 | 25 | 675 | 31.8 | Left Superior Medial Gyrus | 41.5 | Left Superior Medial Gyrus |

ACC: anterior cingulate cortex; FFA: fusiform face area

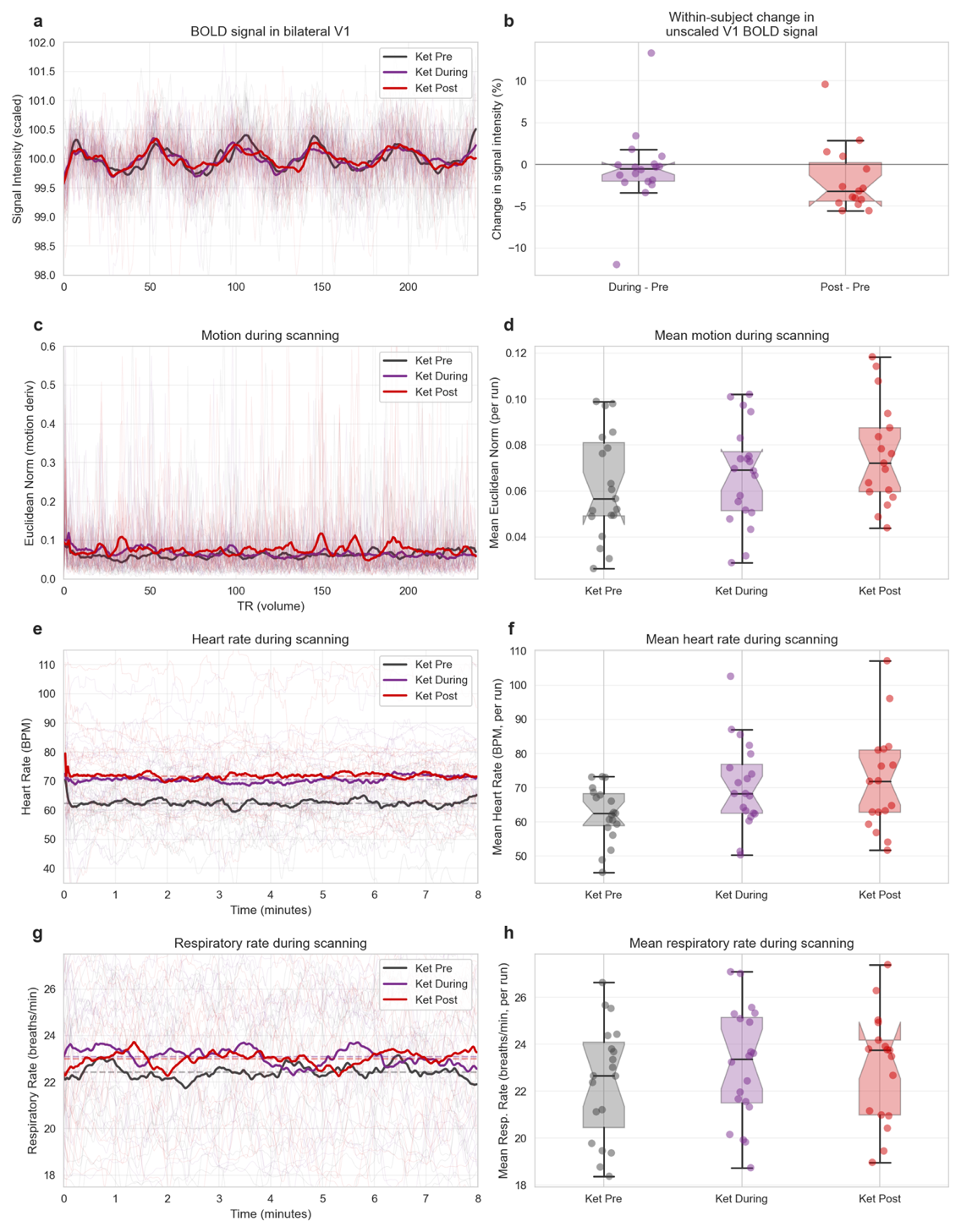

Supplementary Figure S1. Quality control metrics for the ketamine arm across infusion timepoints (pre-infusion/baseline, during, post). (a) Mean blood-oxygen-level-dependent (BOLD) signal intensity in bilateral primary visual cortex (V1), scaled to percent signal change. Thin lines represent individual scan sessions; thick lines represent group means. (b) Within-subject percent change in mean unscaled BOLD signal intensity in V1 from the ketamine session. (c) Framewise motion (Euclidean norm of motion parameter derivatives) across volumes for each timepoint. (d) Distribution of mean per-run framewise motion across timepoints. Each point represents one scan session. (e) Heart rate (beats per minute) during scanning, calculated with a 20-second moving window. (f) Distribution of mean per-run heart rate across timepoints. (g) Respiratory rate (breaths per minute) during scanning, calculated with a 40-second moving window. (h) Distribution of mean per-run respiratory rate across timepoints.

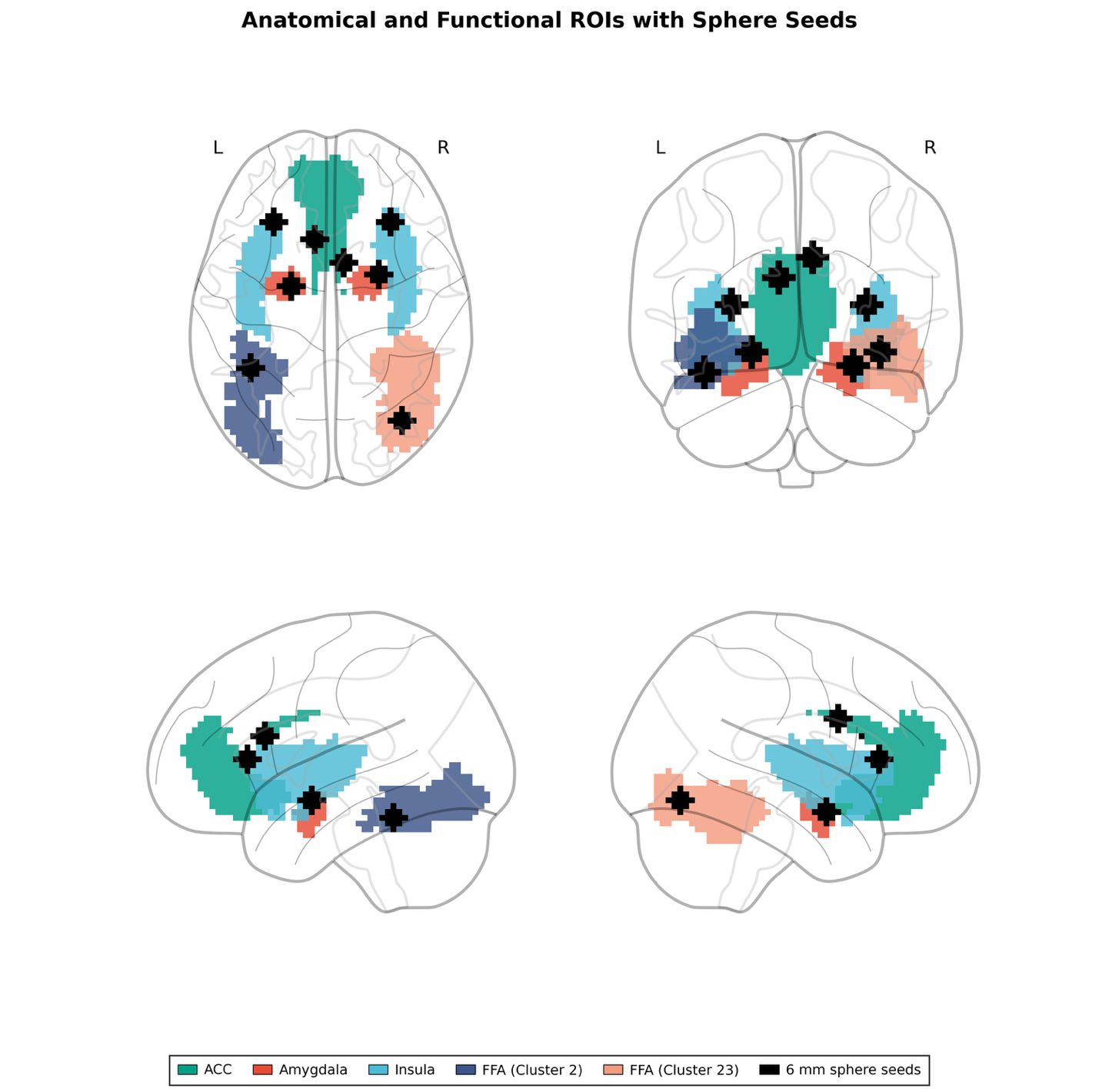

Supplementary Figure S2. Anatomical and functional regions of interest used in the psychophysiological interactions (PPI) analyses, with 6mm sphere seeds overlaid. Anatomical regions of interest (ROIs) were derived from the Juelich Brain Cytoarchitectonic Atlas (amygdala, insula, anterior cingulate cortex (ACC)) and functional ROIs from a Neurosynth meta-analytic map of the fusiform face area (FFA). The two FFA clusters represent spatially distinct regions within the Neurosynth association map that survived a minimum cluster size threshold of 200 voxels after thresholding. Gray spheres indicate the 6mm radius seeds used for PPI time series extraction, centered on peak task-evoked activation within each ROI.

MNI coordinates for each sphere’s centroid:

L ACC: -7.5, 19.5, 19.5

L amygdala: -19.5, -4.5, -13.5

L insula: -28.5, 28.5, 7.5

R ACC: 7.5, 7.5, 28.5

R amygdala: 25.5, 1.5, -19.5

R insula: 31.5, 28.5, 7.5

FFA cluster 23 (R): 37.5, -73.5, -13.5

FFA cluster 2 (L): -40.5, -46.5, -22.5

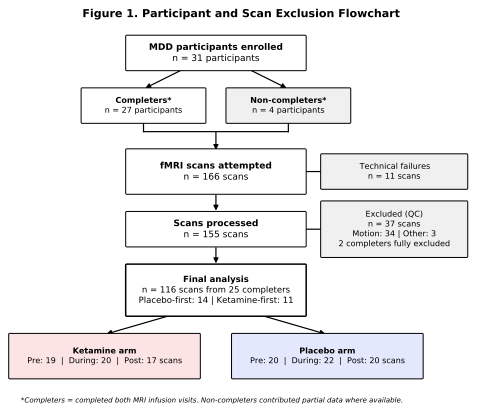

Supplemental Figure S3. Flow diagram showing scan attrition through study and final sample sizes by drug condition and timepoint. MDD: major depressive disorder; fMRI: functional magnetic resonance imaging.
